# A Population-Based Analysis of Changing 5-Year Cancer and Other-Cause Mortality Among Colorectal Cancer Survivors

**DOI:** 10.64898/2026.12.22.26371307

**Authors:** Junfeng Yu, Zhiwei Zhang, Jianzhong Zhang

## Abstract

**Background:** Survivors of colorectal cancer (CRC) remain at risk of death from both CRC and other causes. How these risks change with time since diagnosis and whether stage-level patterns vary by tumor characteristics and age remain unclear.

**Patients and Methods:** In this retrospective cohort study, we used data from 17 US Surveillance, Epidemiology, and End Results registries to identify 109,855 adults diagnosed with stage I–III colorectal adenocarcinoma in 2010–2015. At monthly landmarks from diagnosis through 60 months, we estimated stage-specific risks of CRC and other-cause death over the next 5 years using the Aalen-Johansen estimator. We compared subgroups defined by age and tumor characteristics using standardized risks from direct binomial regression.

**Results:** Across all stages, longer survival was associated with declining 5-year CRC mortality and rising other-cause mortality. The estimated 5-year risk of other-cause death matched or exceeded that of CRC death from diagnosis in stage I, from month 14 in stage II, and at month 60 in stage III. From 12 to 60 months, the combined 5-year risk of death from these causes fell in stage III (−9.4 percentage points, 95% CI, −10.2 to −8.7), changed little in stage II (−0.4, 95% CI, −1.2 to 0.3), and rose in stage I (+2.4, 95% CI, 1.8–3.1). Within stages, CRC mortality varied with both tumor characteristics and age, whereas other-cause mortality varied predominantly with age. In stage II, other-cause mortality predominated from diagnosis for T3 tumors but only from month 44 for T4 tumors and month 52 for rectal tumors. The small overall change in stage II masked a decline in combined risk at ages 18–49 (−3.9 percentage points) and an increase at ages ≥85 (+15.4 percentage points). At 60 months, CRC mortality remained elevated for T4 and N2 disease, tumors distal to the right colon, and stage II disease with <12 lymph nodes examined. In stage III, excess risk diminished for mucinous tumors, the association with high grade reversed, and right colon tumors had the highest observed CRC mortality at 12 months but the lowest at 60 months. Age differences narrowed for CRC mortality but widened for other-cause mortality. Among survivors diagnosed at ages 18–49, CRC mortality still predominated at 60 months across stages, even in stage I (3.6% vs 2.1%).

**Conclusions:** Neither stage averages nor a uniform 5-year cutoff captures how the balance between CRC and other-cause mortality changes over time. Incorporating time since diagnosis, tumor characteristics, and age alongside stage can help clinicians align follow-up priorities with each survivor’s changing risks.

## Background

With continued advances in screening, surgery, and systemic therapy, more patients with nonmetastatic colorectal cancer (CRC) are becoming long-term survivors.^1^ For patients who have already survived several years, estimates made at diagnosis do not describe the risks they now face. Conditional survival analyses address this limitation by updating prognosis according to time already survived. They show that the risk of CRC death declines and that prognostic gaps across stages narrow with longer survival.^2–6^ Meanwhile, noncancer causes, particularly heart disease, account for a growing proportion of deaths during extended follow-up.^7,8^

Survivorship care requires balancing recurrence surveillance with the management of cardiovascular and other chronic conditions. Setting these clinical priorities depends on knowing the absolute risks of both CRC death and other-cause death in the same patients over time. Conditional survival is usually presented as cancer-specific or relative survival, whereas cause-of-death studies describe the distribution of causes among decedents rather than absolute risks among survivors. Two studies from England estimated both risks at selected time points.^9,10^ Such estimates leave open when, if ever, the risk of other-cause death over the next 5 years overtakes that of CRC death.

Even when both risks are estimated, stage-level averages may obscure clinically important differences in how they evolve across subgroups. Patients within each stage differ widely in age and tumor features. In stage II colon cancer, for example, T4 disease, poor differentiation, and inadequate lymph node sampling inform adjuvant therapy decisions at diagnosis.^11^ Whether these features retain their prognostic value as surveillance tapers around year 5 remains unclear.^12,13^ The timing of the shift toward other-cause mortality may vary even among patients with the same stage at diagnosis.

We therefore conducted a population-based landmark analysis of patients with stage I–III CRC. At monthly landmarks from diagnosis through 60 months, we estimated conditional 5-year risks of CRC death and other-cause death among survivors. We aimed to characterize how both risks change with time since diagnosis within each stage, identify patient and tumor characteristics associated with each risk, and evaluate how well stage-level estimates generalize across subgroups. We developed an interactive lookup tool to display both risks alongside stage averages.

## Patients and Methods

### Data source and study population

This retrospective cohort study used data from 17 registries of the Surveillance, Epidemiology, and End Results (SEER) Program, with follow-up through 2022. We followed the STROBE reporting guideline.^14^ We included adults aged ≥18 years diagnosed during 2010–2015 with a first primary stage I–III adenocarcinoma (AJCC 7th edition) of the colon (C18.0, C18.2–C18.7), rectosigmoid junction (C19.9), or rectum (C20.9). Patients diagnosed solely at autopsy or by death certificate, those without a valid survival time, and those with tumors of the appendix or overlapping or unspecified colonic sites were excluded (Supplementary Methods). The cohort comprised all 109,855 eligible patients (33,221 stage I, 36,199 stage II, and 40,435 stage III). Because deidentified SEER data were used under a data use agreement, institutional review board approval and informed consent were not required.

### Outcomes

The primary outcomes were CRC death and death from other known causes (other-cause death), as defined by the SEER cause-specific death classification and the SEER other cause of death classification, respectively.^15^ Deaths of unknown cause (n=791) were treated as a separate competing event, and patients alive at the end of follow-up or lost to follow-up were censored.

### Landmark design

We analyzed each stage separately at monthly landmarks from 0 to 60 months after diagnosis.^16,17^ Survival time was recorded in whole months. Each risk set comprised patients alive and under follow-up beyond the landmark. The initial risk set included 107,465 patients after exclusion of 2,390 with zero completed months of follow-up.

### Patient and tumor characteristics

Baseline characteristics included age at diagnosis, primary site, T category, grade, and histology in all stages and N category in stage III (Table 1). In stage II, we also assessed the number of lymph nodes examined (<12 vs ≥12) among patients with resected node-negative tumors and a classifiable node count (n=34,166). We compared T4 vs T3 and high- vs low-grade tumors in this same cohort (Supplementary Methods).

**Table 1.** Patient Characteristics at Diagnosis by Stage.

| **Characteristic** | **Stage I** | **Stage II** | **Stage III** |
|---|---|---|---|
| **No. of patients** | **33,221** | **36,199** | **40,435** |
| **Age at diagnosis, y** |  |  |  |
| 18–49 | 2,730 (8.2) | 3,601 (9.9) | 6,073 (15.0) |
| 50–64 | 12,105 (36.4) | 10,914 (30.2) | 14,555 (36.0) |
| 65–74 | 9,105 (27.4) | 9,106 (25.2) | 9,489 (23.5) |
| 75–84 | 6,579 (19.8) | 8,309 (23.0) | 7,038 (17.4) |
| ≥85 | 2,702 (8.1) | 4,269 (11.8) | 3,280 (8.1) |
| **Sex** |  |  |  |
| Female | 15,793 (47.5) | 17,520 (48.4) | 19,272 (47.7) |
| Male | 17,428 (52.5) | 18,679 (51.6) | 21,163 (52.3) |
| **Race** |  |  |  |
| White | 26,240 (79.0) | 28,985 (80.1) | 31,230 (77.2) |
| Black | 3,419 (10.3) | 3,658 (10.1) | 4,505 (11.1) |
| Asian or Pacific Islander | 3,019 (9.1) | 3,102 (8.6) | 4,214 (10.4) |
| American Indian or Alaska Native | 260 (0.8) | 355 (1.0) | 368 (0.9) |
| Unknown | 283 (0.9) | 99 (0.3) | 118 (0.3) |
| **Hispanic ethnicity** |  |  |  |
| Hispanic | 3,679 (11.1) | 4,519 (12.5) | 5,306 (13.1) |
| Non-Hispanic | 29,542 (88.9) | 31,680 (87.5) | 35,129 (86.9) |
| **Year of diagnosis** |  |  |  |
| 2010–2012 | 16,905 (50.9) | 18,440 (50.9) | 19,797 (49.0) |
| 2013–2015 | 16,316 (49.1) | 17,759 (49.1) | 20,638 (51.0) |
| **Primary site** |  |  |  |
| Right colon | 12,663 (38.1) | 17,431 (48.2) | 16,245 (40.2) |
| Left colon | 10,292 (31.0) | 9,577 (26.5) | 10,916 (27.0) |
| Rectosigmoid | 2,487 (7.5) | 2,681 (7.4) | 3,721 (9.2) |
| Rectum | 7,779 (23.4) | 6,510 (18.0) | 9,553 (23.6) |
| **T category** |  |  |  |
| T1 | 19,965 (60.1) | — | 1,879 (4.6) |
| T2 | 13,256 (39.9) | — | 3,765 (9.3) |
| T3 | — | 30,480 (84.2) | 26,376 (65.2) |
| T4 | — | 5,719 (15.8) | 8,118 (20.1) |
| T0 or TX | — | — | 297 (0.7) |
| **N category** |  |  |  |
| N1 | — | — | 26,429 (65.4) |
| N1c | — | — | 1,564 (3.9) |
| N2 | — | — | 12,442 (30.8) |
| **Grade** |  |  |  |
| G1–G2 | 27,673 (83.3) | 29,371 (81.1) | 29,292 (72.4) |
| G3–G4 | 2,369 (7.1) | 5,406 (14.9) | 9,461 (23.4) |
| Unknown | 3,179 (9.6) | 1,422 (3.9) | 1,682 (4.2) |
| **Histology** |  |  |  |
| Adenocarcinoma NOS | 15,724 (47.3) | 28,584 (79.0) | 31,193 (77.1) |
| Adenocarcinoma in polyp/adenoma | 16,129 (48.6) | 3,846 (10.6) | 4,884 (12.1) |
| Mucinous adenocarcinoma | 1,101 (3.3) | 3,258 (9.0) | 3,278 (8.1) |
| Signet ring cell carcinoma | 74 (0.2) | 198 (0.5) | 600 (1.5) |
| Other adenocarcinoma | 193 (0.6) | 313 (0.9) | 480 (1.2) |
| **Surgery** |  |  |  |
| Resection | 25,557 (76.9) | 34,259 (94.6) | 38,522 (95.3) |
| Local treatment | 5,581 (16.8) | 252 (0.7) | 178 (0.4) |
| No surgery | 1,983 (6.0) | 1,613 (4.5) | 1,638 (4.1) |
| Surgery NOS or unknown | 100 (0.3) | 75 (0.2) | 97 (0.2) |
| **Chemotherapy** |  |  |  |
| Yes | 2,355 (7.1) | 10,812 (29.9) | 28,283 (69.9) |
| No or unknown | 30,866 (92.9) | 25,387 (70.1) | 12,152 (30.1) |
| **Radiotherapy** |  |  |  |
| Recorded | 2,207 (6.6) | 6,510 (18.0) | 9,608 (23.8) |
| None, refused or unknown | 31,014 (93.4) | 29,689 (82.0) | 30,827 (76.2) |

Values are No. (%) unless otherwise indicated. Dashes indicate categories that do not apply to the stage. Abbreviations: NOS, not otherwise specified.

### Statistical analysis

For each stage, subgroup, and landmark, we estimated conditional 5-year cumulative incidences of CRC and other-cause death using the Aalen-Johansen estimator.^18^ These estimates describe the observed absolute risks in each group. We derived 95% confidence intervals (CIs) from 5,000 patient-level bootstrap resamples.

We derived three summary measures from the Aalen-Johansen estimates (Supplementary Methods). The estimated crossover month was the earliest landmark from which 5-year other-cause mortality remained at least as high as CRC mortality through month 60. We defined combined 5-year mortality as the sum of the risks of CRC death and death from other known causes. We subtracted the 12-month estimate from the 60-month estimate to quantify the change. To assess the relative decline in CRC mortality, we divided the 5-year risk of CRC death among 60-month survivors by that among 12-month survivors.

To estimate standardized risks, we fitted a direct binomial regression model across landmarks for each stage, characteristic, and cause of death.^19,20^ We modeled landmark time with a restricted cubic spline, allowed associations with age and the characteristic of interest to vary with time survived, and used inverse probability weights to account for censoring. Models adjusted for age group, year of diagnosis, sex, race, Hispanic ethnicity, marital status, and county rural-urban classification. We modeled tumor characteristics separately without mutual adjustment. For model fitting, patients contributed data only at landmarks for which their year of diagnosis allowed 5 subsequent years of follow-up. We then standardized risks to the covariate distribution of eligible survivors from all diagnosis years at that landmark. We compared each category with a clinical reference category and with the stage average estimated from the same model. The stage averages for grade excluded patients with unknown grade, and those for T category in stage III excluded patients with T0 or TX tumors. We obtained CIs from 1,000 patient-level bootstrap resamples (Supplementary Methods).

For each stage, characteristic, and cause of death, we conducted two Wald tests. The overall association test jointly assessed the main effects of the characteristic and their interactions with landmark time. The temporal-change test assessed whether standardized risk differences relative to the clinical reference category changed from month 12 to months 36 and 60. All tests were two-sided. We applied the Holm adjustment separately to the 32 tests of overall association and the 32 tests of temporal change.

Sensitivity analyses reassigned unknown-cause deaths to CRC or other causes, truncated censoring weights at the 99th percentile, and restricted standardized models to 2010–2012 diagnoses. We repeated the stage II lymph node analysis in two subsets, one restricted to colon cancer and the other excluding patients who received preoperative radiotherapy. Genie (version 0.6.4, Genie, August–December 2026) assisted with Python 3.12 coding, data management, interactive lookup tool development, and language editing. The authors independently verified the code.

## Results

### Study population

Table 1 summarizes baseline characteristics. Across stages I, II, and III, there were 3,624, 7,924, and 14,462 CRC deaths; 8,567, 9,578, and 6,798 other-cause deaths; and 194, 283, and 314 unknown-cause deaths. Median follow-up ranged from 117 to 118 months across stages (Supplementary Methods, section 2). Supplementary Table S1 shows the numbers of patients at risk and deaths by cause at selected landmarks.

### Overall changes in conditional 5-year risks

Across stages, conditional 5-year CRC mortality declined with longer survival while other-cause mortality rose (Figure 1; Supplementary Table S2). In stage I, other-cause mortality exceeded CRC mortality from diagnosis. From 12 to 60 months, CRC mortality fell from 5.9% (95% CI, 5.6%–6.2%) to 4.5%, whereas other-cause mortality rose from 13.1% (95% CI, 12.7%–13.5%) to 17.0%.

**Figure 1.**
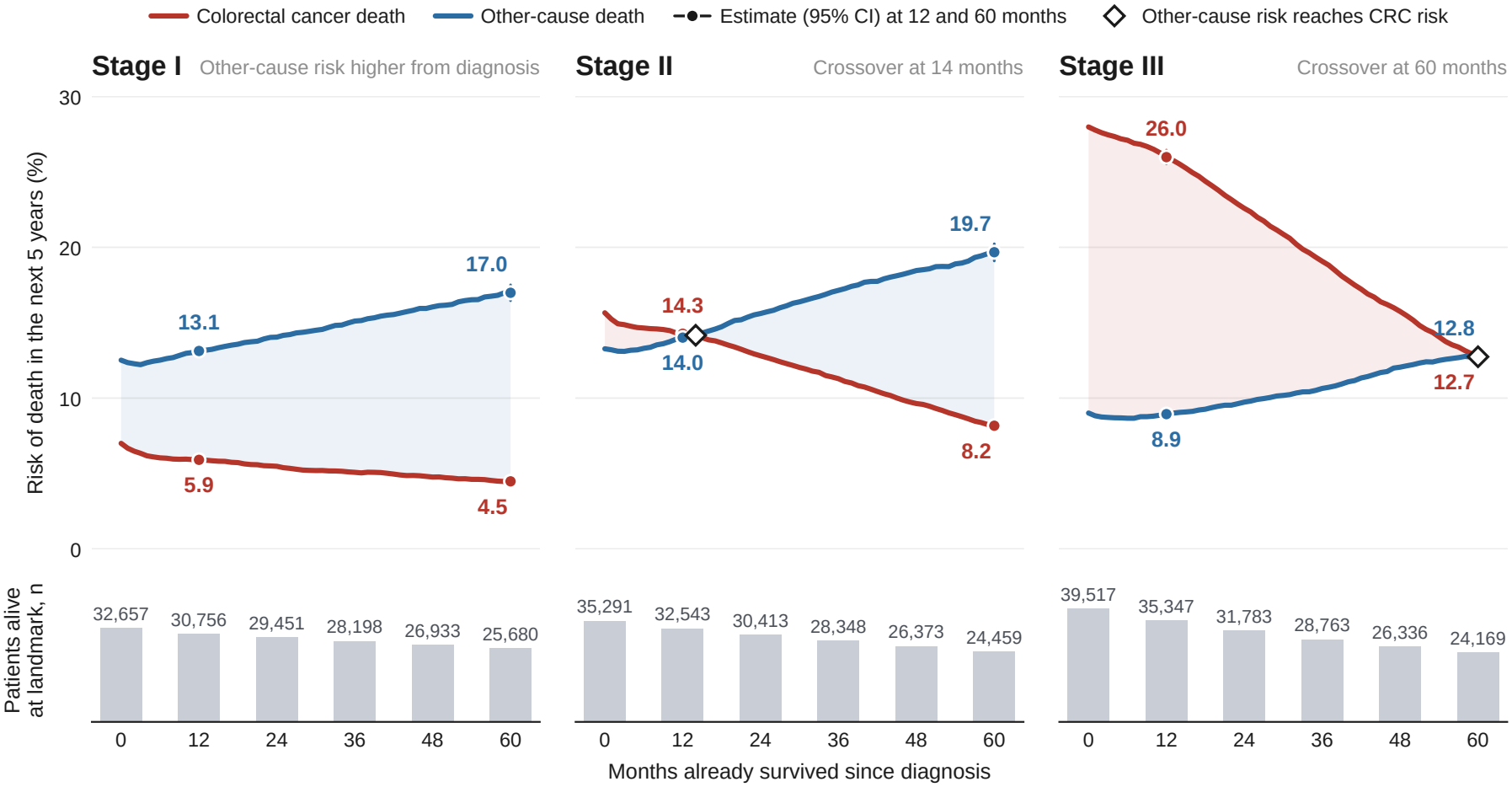
Risk of death in the next 5 years by months already survived, stratified by stage. Curves show Aalen-Johansen estimates of the 5-year risk of colorectal cancer (CRC) death (red) and other-cause death (blue) among patients alive and under follow-up at each monthly landmark from 0 to 60 months after diagnosis. Shading indicates which cause carried the higher risk. Circles denote estimates at 12 and 60 months; 95% CIs are narrower than the symbols in most cases. Diamonds mark the earliest landmark from which the risk of other-cause death remained at least as high as that of CRC death; stage I met this criterion from diagnosis. Bars in the lower panels indicate the number of patients alive and under follow-up at 12-month intervals. Deaths of unknown cause were treated as a separate competing event. Estimates at 12, 36, and 60 months are provided in Table S2. Abbreviations: CI, confidence interval; CRC, colorectal cancer. Alt text: Across all three stages, five-year colorectal cancer mortality decreases with longer survival, while other-cause mortality increases. Other-cause mortality equals or exceeds colorectal cancer mortality from diagnosis in stage I, at 14 months in stage II, and at 60 months in stage III.

In stage II, CRC mortality exceeded other-cause mortality at diagnosis (15.7% vs 13.3%), but other-cause mortality predominated from 14 months onward. Among 60-month survivors, 5-year risks were 8.2% for CRC death and 19.7% for other-cause death.

In stage III, 5-year risks at month 12 were 26.0% (95% CI, 25.5%–26.4%) for CRC death and 8.9% (95% CI, 8.6%–9.2%) for other-cause death. By 60 months, risks converged to 12.7% and 12.8% (difference, −0.1 percentage points [pp]; 95% CI, −0.8 to 0.6).

### Characteristics associated with each cause of death

In standardized comparisons with stage averages, CRC mortality varied with both tumor characteristics and age, whereas other-cause mortality varied predominantly with age (Figure 2, Supplementary Figure S1, and Supplementary Tables S3–S6).

**Figure 2.**
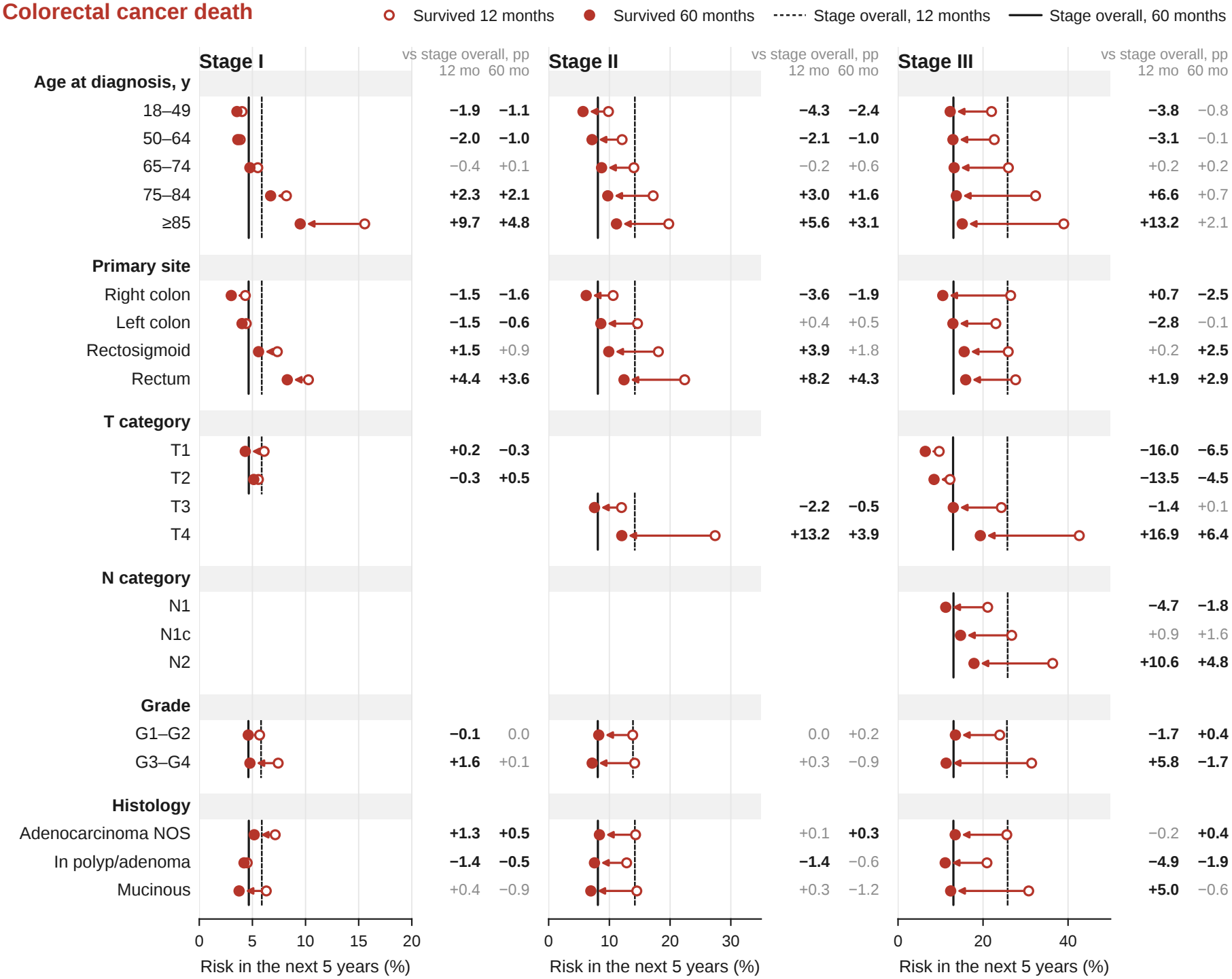
Risk of CRC death in the next 5 years after surviving 12 and 60 months, by patient and tumor characteristics. Open and filled circles show standardized subgroup risks at 12 and 60 months, respectively, estimated from stage-specific models. Arrows depict changes between the two landmarks, and dashed (12 months) and solid (60 months) vertical lines mark the overall stage risk estimated from the same models. Columns report the difference between each subgroup and the overall stage risk in percentage points (pp); bold values indicate 95% CIs excluding 0. Comparisons with clinical reference categories and factor-level tests are presented in Tables S4 and S5. Blank rows denote categories not applicable to that stage. Note that the x-axis scale differs across stages. Abbreviations: CI, confidence interval; CRC, colorectal cancer; NOS, not otherwise specified; pp, percentage points. **Alt text:** Arrows connect standardized five-year colorectal cancer mortality estimates at 12 and 60 months. Excess mortality persists for advanced T and N categories, whereas differences associated with high grade diminish or reverse.

#### CRC death

Tumor extent and age were associated with the largest deviations from the stage average. In stage III, standardized 5-year CRC mortality exceeded the stage average by 16.9 pp at 12 months and 6.4 pp (95% CI, 4.7–8.2) at 60 months for T4 tumors, by 10.6 and 4.8 pp (95% CI, 3.6–6.0) for N2 tumors, and by 13.2 and 2.1 pp (95% CI, −1.0 to 5.7) for patients aged ≥85 years. Over the same interval, the differences from the stage III average reversed for both right colon tumors (+0.7 to −2.5 pp) and high-grade tumors (+5.8 to −1.7 pp). For some subgroups, observed 5-year CRC mortality exceeded the average for the next higher stage. At 12 months, the risk was 15.2% among patients aged ≥85 years with stage I disease vs 14.3% for stage II overall, and 27.2% among patients with stage II T4 disease vs 26.0% for stage III overall (Supplementary Figure S2 and Supplementary Table S2).

After Holm adjustment, standardized CRC risk differences versus clinical reference categories varied significantly across months 12, 36, and 60 for all characteristics except primary site and grade in stage I and histology in stage II (Supplementary Table S5).

#### Other-cause death

In contrast, age accounted for the largest differences in standardized other-cause mortality. Relative to stage averages, the risk among patients aged ≥85 years was 22–30 pp higher at 12 months and 42–45 pp higher at 60 months. Across all tumor characteristics, deviations from the stage average remained small (−2.2 to +1.3 pp at 12 months; −1.5 to +1.5 pp at 60 months), and age was the only characteristic with significant temporal variation across all three stages after Holm adjustment (Supplementary Table S5).

### Subgroup variation in competing risks within stages

Consistent with these contrasting associations, crossover timing, changes in combined risk, and relative declines in observed CRC mortality varied widely within stages (Figure 3 and Supplementary Table S7).

**Figure 3.**
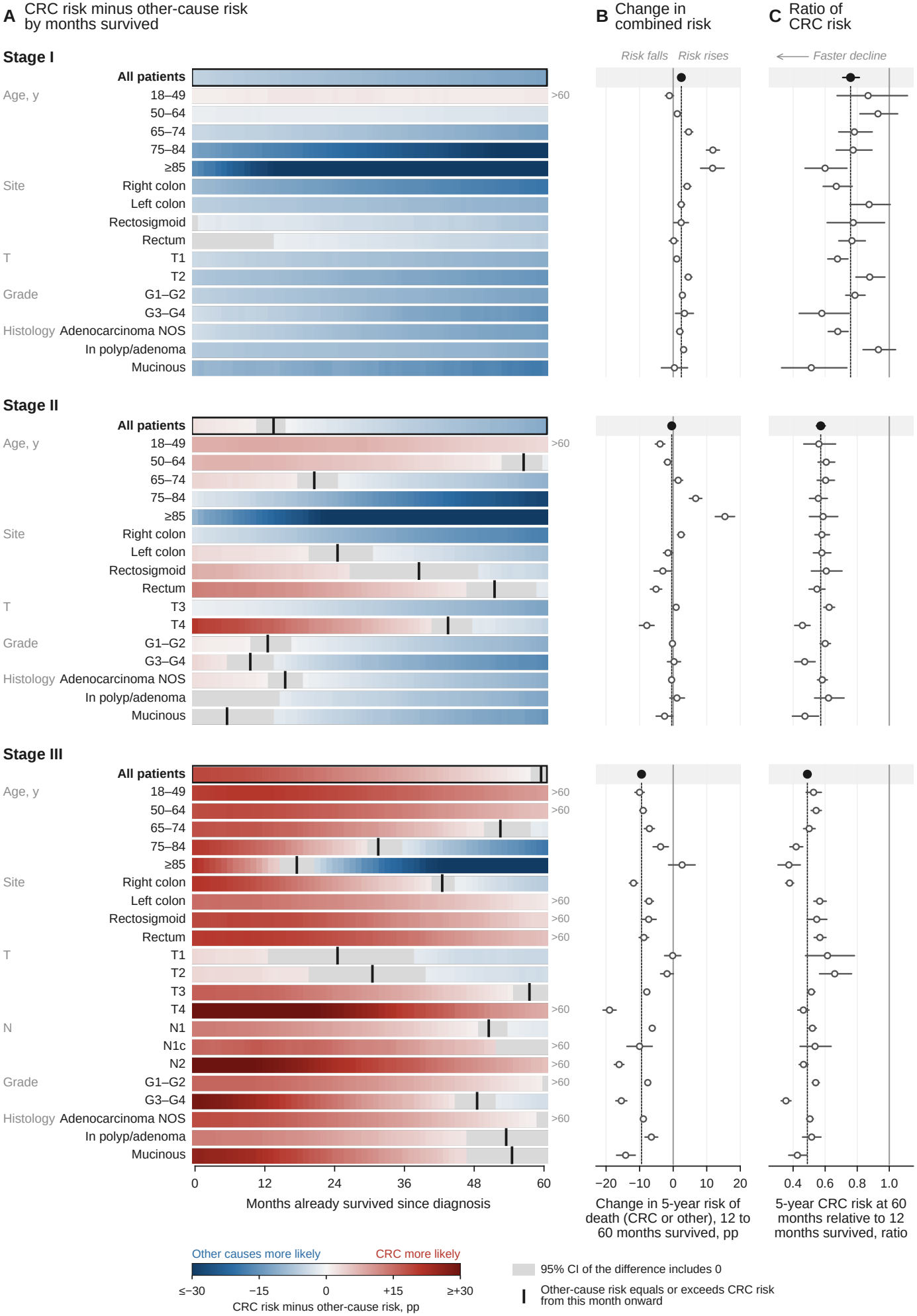
Competing risks of death within subgroups. (A) Difference between the 5-year risk of CRC death and that of other-cause death at each landmark: red indicates a higher risk of CRC death, blue a higher risk of other-cause death, and gray a 95% CI including 0. Black vertical bars mark the earliest landmark from which the risk of other-cause death remained at least as high as that of CRC death at all subsequent landmarks; rows without a bar or label had a risk of other-cause death at least as high as that of CRC death at every landmark from diagnosis, and “>60” denotes subgroups in which the risk of CRC death was higher at 60 months. The outlined row represents all patients in the stage. (B) Change in the combined 5-year risk of CRC and other-cause death between the 12- and 60-month landmarks, with 95% CIs. (C) Ratio of the 5-year risk of CRC death at the 60-month landmark to that at the 12-month landmark, with 95% CIs. In panels B and C, dotted lines mark the overall stage value. Estimates are derived from the Aalen-Johansen estimator, with 95% CIs from 5,000 patient-level bootstrap resamples. Abbreviations: CI, confidence interval; CRC, colorectal cancer; NOS, not otherwise specified; pp, percentage points. **Alt text:** Heatmaps and point estimates show how the timing of crossover, changes in combined mortality, and relative declines in colorectal cancer mortality vary among subgroups within each stage.

#### Crossover month

In stage I, other-cause mortality predominated from diagnosis except among patients aged 18–49 years, whose CRC mortality remained 1.4 pp higher than other-cause mortality (95% CI, 0.4–2.4) at 60 months. In stage II, other-cause mortality predominated from diagnosis for T3 tumors and for right colon tumors. For T4 and rectal tumors, the estimated crossover occurred at 44 and 52 months, respectively. In stage III, crossover occurred at 18 months for patients aged ≥85 years and at 43 months for right colon tumors, but not by 60 months for patients with T4 or N2 tumors, those with tumors distal to the right colon, or those diagnosed before age 65. Among 60-month survivors with N2 disease, for example, the subsequent 5-year risks were 17.0% for CRC death and 10.9% for other-cause death.

#### Combined risk

From 12 to 60 months, combined 5-year mortality rose in stage I (+2.4 pp, 95% CI, 1.8–3.1), changed little in stage II (−0.4 pp, 95% CI, −1.2 to 0.3), and declined in stage III (−9.4 pp, 95% CI, −10.2 to −8.7). The stage II average masked opposite changes at ages 18–49 (−3.9 pp, 95% CI, −5.3 to −2.5) and ≥85 years (+15.4 pp, 95% CI, 12.5–18.3). In stage III, combined risk declined by 19.0 pp for T4 tumors but changed little for T1 tumors (−0.2 pp, 95% CI, −2.6 to 2.3).

#### Risk ratio for CRC death

Relative declines in observed CRC mortality were greater at more advanced stages. The risk ratios comparing 60-month with 12-month survivors were 0.76 (95% CI, 0.71–0.81) in stage I, 0.57 (95% CI, 0.55–0.60) in stage II, and 0.49 (95% CI, 0.47–0.51) in stage III. Within stage I, there was little evidence of a decline among patients aged 50–64 years (0.93, 95% CI, 0.82–1.05) or those with adenocarcinoma arising in a polyp or adenoma (0.93, 95% CI, 0.84–1.04). Within stage III, ratios were 0.36 vs 0.54 for high- vs low-grade tumors and 0.38 vs 0.57 for right colon vs rectal tumors.

### Distinct long-term risk patterns by tumor characteristics and age

Comparisons with clinical reference groups revealed three patterns. Excess CRC mortality persisted for T4 and N2 disease, whereas differences by histology and grade narrowed or reversed. At the 5-year landmark, the pattern of CRC mortality by primary site was consistent across stages. Age differences narrowed for CRC mortality but widened for other-cause mortality (Figure 4 and Supplementary Tables S8a–S9b).

**Figure 4.**
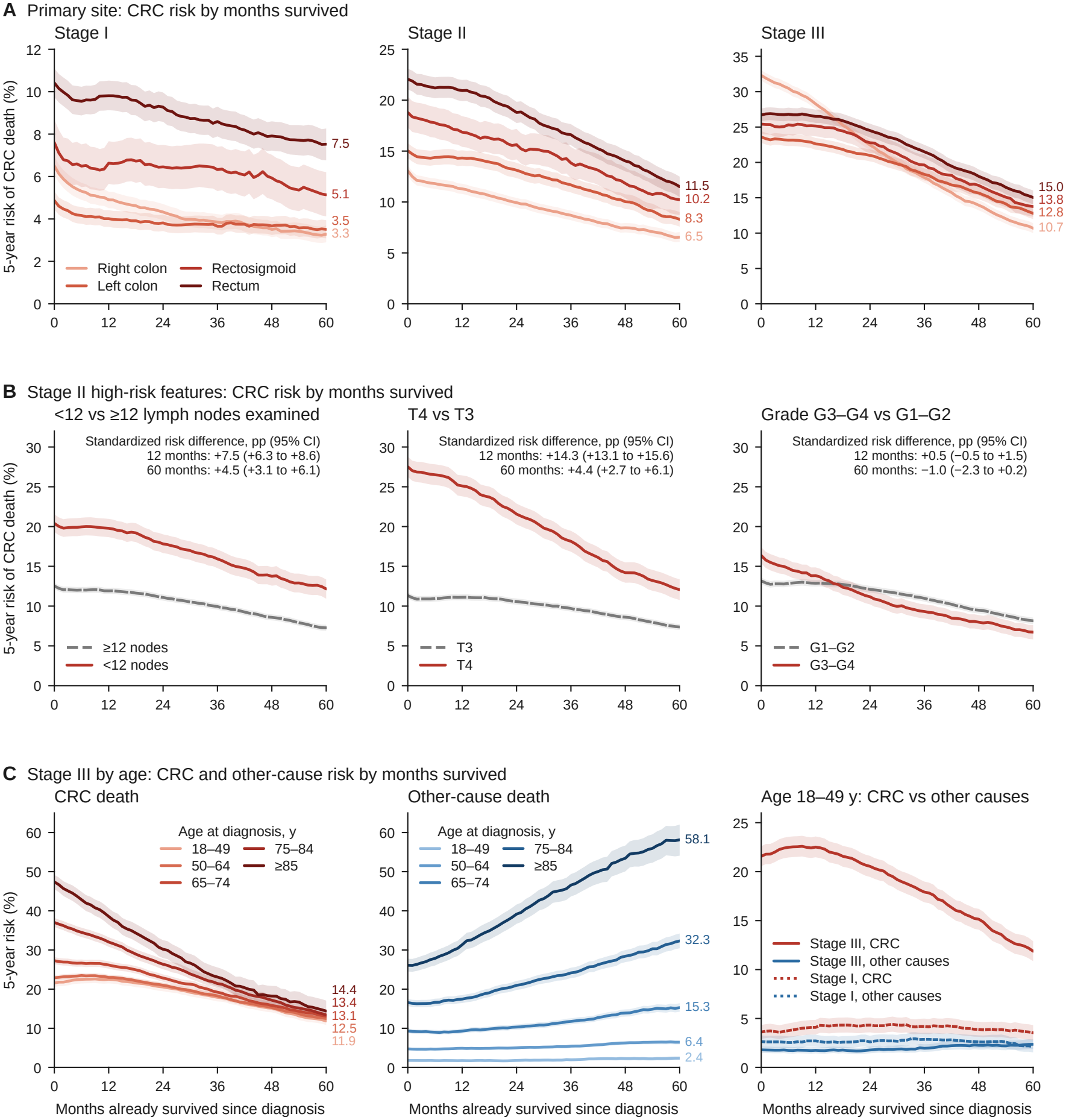
Three subgroup patterns not captured by stage-level estimates. (A) Five-year risk of CRC death by primary site in each stage. (B) Five-year risk of CRC death by three high-risk features in stage II (number of lymph nodes examined, T category, and grade), restricted to patients with resected N0 disease and a classifiable node count (n=34,166); standardized risk differences are displayed in each panel. (C) Five-year risks of CRC death and other-cause death by age in stage III, and both risks among patients aged 18 to 49 years with stage I or stage III disease. Curves show Aalen-Johansen estimates with pointwise 95% CIs; values at the right of each curve indicate 60-month landmark risks. Abbreviations: CI, confidence interval; CRC, colorectal cancer; pp, percentage points. **Alt text:** Risk curves illustrate differences by primary site, persistent excess mortality associated with T4 disease and inadequate lymph node examination in stage II, and narrowing age differences in colorectal cancer mortality alongside widening differences in other-cause mortality in stage III.

#### Tumor extent, nodal status, and histology

Among 60-month survivors with resected node-negative stage II disease, standardized CRC mortality differences were similar for T4 vs T3 tumors (4.4 pp, 95% CI, 2.7–6.1) and <12 vs ≥12 nodes examined (4.5 pp, 95% CI, 3.1–6.1). In stage III, observed 5-year CRC mortality among 60-month survivors ranged from 5.6% for T1 to 19.9% for T4 tumors. Standardized differences narrowed from 12 to 60 months for T4 vs T1 (33.0 to 12.9 pp, 95% CI at 60 months, 10.4–15.3) and N2 vs N1 (15.3 to 6.6 pp, 95% CI, 5.1–8.3). The difference in CRC mortality between high- and low-grade tumors was small at 60 months in stages I and II. In stage III, it reversed between 12 and 60 months (+7.5 to −2.2 pp, 95% CI, −3.7 to −0.6). Over the same interval in stage III, the excess risk for mucinous adenocarcinoma relative to adenocarcinoma not otherwise specified diminished (+5.2 to −1.1 pp, 95% CI, −3.2 to 1.3).

#### Primary site

At 60 months, observed CRC mortality was lowest for right colon and highest for rectal tumors in each stage. In stage III, patients with right colon tumors had the highest observed risk at 12 months (28.3%) and the lowest at 60 months (10.7%). Standardized differences for rectal vs right colon tumors changed little in stage I (5.9 to 5.3 pp), narrowed in stage II (11.8 to 6.2 pp), and widened in stage III (1.2 to 5.4 pp, 95% CI at 60 months, 3.8–7.0) (Supplementary Tables S2 and S4). Right colon tumors also carried the highest observed 5-year risk of other-cause death among 60-month survivors in each stage, although between-site differences narrowed after standardization.

#### Age and competing causes of death

Age differences narrowed for CRC mortality but widened for other-cause mortality across stages. From 12 to 60 months, the standardized difference in CRC mortality between patients aged ≥85 and 18–49 years fell from 11.5 to 6.0 pp in stage I, from 9.9 to 5.5 pp in stage II, and from 17.0 to 2.8 pp in stage III. In stage III, the corresponding difference in other-cause mortality rose from 29.5 to 55.0 pp (Supplementary Table S4). At 60 months, observed 5-year CRC mortality across age groups in stage III ranged from 11.9% to 14.4%, whereas other-cause mortality ranged from 2.4% to 58.1% (Supplementary Table S2). Among patients diagnosed at ages 18–49, CRC mortality predominated across stages at 60 months, even in stage I (3.6% vs 2.1%). Ratios of CRC mortality to other-cause mortality were 1.7 (95% CI, 1.2–2.4) in stage I and 5.0 (95% CI, 4.0–6.4) in stage III (Supplementary Table S7).

### Sensitivity analyses

At the 60-month landmark, reassigning deaths of unknown cause changed 5-year CRC mortality by ≤1.3 pp. The ordering of the two risks changed only in stage III overall and in the stage III subgroup with adenocarcinoma not otherwise specified. In both groups, the risks were nearly equal in the primary analysis (Supplementary Table S10).

At 60 months, the median absolute change in standardized risk differences was 0.01 pp after truncation of censoring weights and 0.25 pp after restriction to patients diagnosed in 2010–2012. The largest changes after restriction were 0.7 pp for CRC death and 3.4 pp for other-cause death, both for comparisons of patients aged ≥85 vs 18–49 years (Supplementary Table S11). In stage II, the excess CRC mortality associated with <12 nodes examined persisted after restriction to colon cancer and, separately, after exclusion of patients who received preoperative radiotherapy (Supplementary Table S8b).

## Discussion

In this population-based cohort of patients with stage I–III CRC, stage alone did not capture how competing mortality risks changed during survivorship. The 5-year risk of other-cause death exceeded that of CRC death from diagnosis in stage I and overtook it early in follow-up in stage II. In stage III, CRC mortality was initially much higher than other-cause mortality, but the two risks had nearly converged by the 5-year landmark. Within stages, CRC mortality varied with both tumor characteristics and age, whereas other-cause mortality varied predominantly with age. Stage averages therefore obscured substantial differences in when, or even whether, other-cause mortality overtook CRC mortality during the first 5 years of follow-up.

Our findings extend prior work on conditional prognosis and competing mortality in CRC survivorship. Earlier studies documented declining CRC mortality with longer survival,^3–6^ and others quantified the absolute risks of CRC and other-cause death at selected time points.^9,10,21,22^ Li et al also used monthly estimates to identify when cumulative other-cause mortality from diagnosis surpassed CRC mortality across age and stage groups.^21^ Because this comparison includes early deaths, the cumulative incidence of CRC death can remain higher even when survivors are more likely to die of other causes over the next 5 years. By updating both 5-year risks at monthly landmarks, we found that the timing of this shift could differ by years between subgroups within the same stage. These divergent trajectories illustrate why the prognostic relevance of tumor characteristics at diagnosis may change with time survived and why stage-level estimates alone cannot fully characterize the competing risks faced by long-term survivors.

Prior conditional survival studies generally suggest that overall prognosis improves the longer a patient survives.^2,4^ When both causes of death are considered, however, a decline in CRC mortality does not always translate into a lower combined risk of death. In stage III, the high early risk of CRC death fell rapidly enough to offset rising other-cause mortality. In stage I, CRC mortality was already low, and its smaller absolute decline was outweighed by the rise in other-cause mortality. In stage II, the two changes largely offset each other overall, concealing a decline in combined mortality among the youngest patients and an increase among the oldest. For patients with stage I disease or advanced age, longer survival may therefore signal an improving cancer prognosis even as the combined risk of death over the next 5 years rises.

The persistence of excess CRC mortality varied by tumor characteristic. In stage III, the excess risk associated with mucinous histology diminished with longer survival, and the association between high grade and CRC mortality reversed among 5-year survivors. This reversal does not imply a protective effect of high tumor grade. It may reflect the interplay of early survivor selection and underlying molecular heterogeneity. Most CRC recurrences occur within 3 years of surgery,^23^ and poor differentiation is associated with an increased risk of recurrence.^24^ Yet histologic categories encompass biologically distinct subtypes. Poor differentiation does not consistently predict worse outcomes in mismatch repair–deficient colon cancer,^11^ and the prognosis of mucinous adenocarcinoma varies by anatomical site and molecular features.^25,26^ If patients with the most aggressive subtypes disproportionately relapse and die early, those who survive 5 years with an initial diagnosis of high-grade disease may represent a favorably selected group with less aggressive tumor biology.

By contrast, the excess risks associated with T4 and N2 disease persisted through 60 months of survival. T and N categories measure anatomical disease extent and nodal burden, which may reflect the likelihood of residual micrometastatic disease. This interpretation is consistent with the poorer relapse-free survival reported after resection in patients with T4 or N2 disease.^27,28^ In resected node-negative stage II disease, the excess 5-year CRC mortality associated with examining fewer than 12 lymph nodes was similar in magnitude to that associated with T4 disease. A low node count may partly reflect occult node-positive disease and understaging.^29^ Higher lymph node yields have also been linked to stronger host antitumor immune responses and improved disease-free survival, particularly in node-negative disease.^30^ Thus, the number of nodes examined may capture both the accuracy of staging and differences in the host response to the tumor.

Among 5-year survivors, CRC mortality was lowest for right colon tumors in every stage. In stage III, these tumors had been associated with the highest observed CRC mortality at 12 months. This reversal may partly reflect the molecular heterogeneity of right-sided cancers, which are enriched for both BRAF mutations and high microsatellite instability.^25^ The prognostic implications of tumor sidedness in stage III colon cancer vary with BRAF and mismatch repair status.^27^ Early deaths among patients with aggressive right-sided tumors could therefore leave a more favorable mix of tumor subtypes among long-term survivors. Among older long-term survivors, late recurrence has likewise been reported more often after left-sided than after right-sided colon cancer.^31^ The persistently higher CRC mortality we observed for rectal tumors is consistent with evidence that excess mortality lasts longer after rectal than after colon cancer.^5,6^

With longer survival, age differences narrowed for CRC mortality but widened for other-cause mortality. Among survivors diagnosed at ages 18–49, the risk of CRC death remained higher than that of other-cause death largely because other-cause mortality was low. This was true even in stage I, where 5-year survivors in this age group had lower CRC mortality than the stage average. In a nationwide Danish cohort, early-onset CRC was associated with a higher incidence of recurrence within each stage and a shorter time to recurrence overall than late-onset CRC.^32^ A higher risk of recurrence after surgery need not translate into higher CRC mortality among patients who have already survived 5 years. Among patients aged ≥85 years, other-cause mortality predominated early despite their higher initial CRC mortality. Yao et al likewise found that other-cause mortality substantially exceeded CRC mortality among 3-year survivors aged ≥85 years at diagnosis.^22^ In older patients, poorer survival after recurrence despite similar recurrence rates^10^ and less frequent use of adjuvant chemotherapy^33^ may contribute to higher early CRC mortality. Coexisting chronic conditions may increase the risk of death from other causes.

These evolving risks have direct implications for survivorship care. Post-treatment surveillance is concentrated in the first 5 years and structured mainly around initial stage.^12,13^ Goto et al showed that the timing of crossover between conditional disease-specific and non–disease-specific survival after resection differed by stage.^34^ Our finding that the balance of mortality risks also varies within stages argues against treating the 5-year mark as a uniform transition point at which cancer risk becomes negligible. Even a substantial decline in CRC mortality can leave survivors with T4 or N2 disease or distal tumors at appreciable risk over the next 5 years. This residual risk warrants attention when clinicians and survivors discuss follow-up beyond 5 years. Whether extending surveillance improves outcomes for these patients requires prospective evaluation. For older survivors, the early predominance of other-cause death highlights the importance of managing cardiovascular, metabolic, and other chronic conditions from the outset.

To help clinicians use these estimates during follow-up, we developed an online lookup tool (https://edc.medbit.cn/scale/colorectal.html; Supplementary Methods, section 11). By entering a patient’s stage, clinical profile, and time survived since diagnosis, clinicians can view the 1-, 3-, and 5-year cumulative risks of CRC death and other-cause death alongside stage averages and see how the balance changes with additional survival. The tool provides group estimates to support prognostic discussions. It does not predict individual outcomes or recommend a surveillance schedule.

Several limitations warrant consideration. First, the 5-year windows for later landmarks extended into 2020–2022. We could not determine how much of the rise in other-cause mortality at these landmarks was attributable to the COVID-19 pandemic.^35^ Second, cause of death was based on death certificates and may have been misclassified, particularly among older patients.^15^ In stage III, the estimated crossover was sensitive to the classification of deaths of unknown cause. The convergence of the two risks at 5 years is therefore more informative than the precise crossover month. Third, SEER data did not allow us to account for recurrence, comorbidities, molecular features such as mismatch repair and BRAF status, or details of systemic therapy. The proposed biological explanations therefore remain hypotheses. Because we included survivors regardless of recurrence history, patients who died of CRC after the 5-year landmark may have had a recurrence before that landmark. These mortality estimates cannot establish the risk of late recurrence or the benefit of surveillance. Fourth, only patients diagnosed in 2010–2012 had 5 years of potential follow-up after the 60-month landmark. Standardizing estimates to eligible survivors from all diagnosis years assumes that the modeled associations extend to more recent cohorts. Restricting the analysis to the 2010–2012 cohort had little effect on standardized risk differences for CRC death. Estimates for other-cause death were more sensitive to this restriction, particularly when comparing the oldest and youngest patients. Finally, treatment has evolved since 2010–2015, particularly for rectal cancer, and generalizability beyond US SEER registries requires confirmation.

## Conclusions

In nonmetastatic colorectal cancer, initial stage alone does not capture how competing risks of CRC and other-cause death change during survivorship. Excess CRC mortality persisted at 5 years for T4 and N2 disease and tumors distal to the right colon, whereas age differences widened for other-cause mortality. Neither stage averages nor a uniform 5-year threshold captures the risks many survivors face. Incorporating time since diagnosis, tumor characteristics, and age alongside stage can help clinicians align follow-up priorities with each survivor’s changing balance of CRC and other-cause risks.

## Declarations

### Ethics

Not required. This study analyzed only deidentified SEER research data obtained under a data use agreement.

### Data availability

SEER research data are available from the SEER program (https://seer.cancer.gov/data/access.html) upon request under a data use agreement. The accompanying online lookup tool is freely accessible at https://edc.medbit.cn/scale/colorectal.html.

### Author contributions

Jianzhong Zhang conceived and designed the study. Junfeng Yu acquired, analyzed, and interpreted the data. Junfeng Yu and Zhiwei Zhang did the statistical analysis and provided administrative, technical, or material support. Jianzhong Zhang supervised the study. Junfeng Yu and Jianzhong Zhang drafted the manuscript and critically revised it for important intellectual content. All authors approved the final version of the manuscript. Jianzhong Zhang is the guarantor and accepts full responsibility for the finished work and the conduct of the study.

## Acknowledgments

The authors thank the Surveillance, Epidemiology, and End Results (SEER) Program for the availability of the research data. The authors maintain full responsibility for the accuracy and integrity of all analyses and the final content of this manuscript.

