## Supplementary Methods and Figures S1-S2 for "A Population-Based Analysis of Changing 5-Year Cancer and Other-Cause Mortality Among Colorectal Cancer Survivors"


#### Contents


Supplementary Methods

1. Cohort selection
2. Outcomes and follow-up
3. Patient and tumor characteristics
4. Landmark data
5. Observed risks: Aalen-Johansen estimation
6. Standardized risks: regression models
7. Tests
8. Summary measures
9. Number of lymph nodes examined in stage II
10. Sensitivity analyses
11. Supplementary risk lookup
12. Software

Figure S1. Risk of other-cause death by patient and tumor characteristics

Figure S2. Risk of CRC death across stages and subgroups

Tables S1 to S11 (separate file, Supplementary_Tables.xlsx)

Supplementary references

### Supplementary Methods

#### 1. Cohort selection

Data were extracted with SEER*Stat from the SEER Research Data, 17 Registries, November 2024 submission (2000–2022). The extract contained 223,566 tumor records of the colon and rectum diagnosed from 2010 through 2015. The selection steps are shown below.

| Step | Criterion | Records remaining | Excluded |
| --- | --- | --- | --- |
| 0 | Tumor records in the extract, diagnosed 2010 to 2015 | 223,566 | |
| 1 | Malignant behavior | 215,365 | 8,201 |
| 2 | Primary site C18.0 to C18.9, C19.9, or C20.9 | 215,365 | 0 |
| 3 | Eligible adenocarcinoma histology | 191,389 | 23,976 |
| 4 | AJCC 7th edition stage I, II, or III | 139,382 | 52,007 |
| 5 | First primary malignant tumor | 112,691 | 26,691 |
| 6 | Age 18 years or older | 112,670 | 21 |
| 7 | Survival time recorded as a non-negative whole number of months | 112,631 | 39 |
| 8 | Not diagnosed only at autopsy or by death certificate | 112,631 | 0 |
| 9 | Not appendix (C18.1) and not overlapping or unspecified site of the colon (C18.8, C18.9) | 109,855 | 2,776 |

The final cohort included 109,855 patients, with 33,221 in stage I, 36,199 in stage II, and 40,435 in stage III. Eligible ICD-O-3 histology codes were 8140, 8141, 8143, 8144, 8145, 8147, 8148, 8210, 8211, 8220, 8221, 8230, 8231, 8250, 8251, 8252, 8253, 8254, 8255, 8260, 8261, 8262, 8263, 8264, 8265, 8310, 8323, 8330, 8340, 8341, 8342, 8343, 8344, 8350, 8360, 8361, 8370, 8460, 8461, 8470, 8471, 8480, 8481, 8482, 8490, 8510, 8520, 8570, 8571, 8572, 8573, 8574, 8575, 8576.

#### 2. Outcomes and follow-up

Death from colorectal cancer (CRC) was defined with the SEER cause-specific death classification, and death from other known causes with the SEER other cause of death classification.[1] Other known causes included cardiovascular disease (9,742 deaths), other cancers (2,981), and all remaining known causes (12,220). The 791 deaths of unknown cause were kept as a third competing event and were not added to either outcome. Patients alive at the end of follow-up or lost to follow-up were censored. Survival time was recorded in whole months. Median follow-up, estimated with the reverse Kaplan-Meier method, was 118 months in stage I, 118 months in stage II, and 117 months in stage III. The longest survival time was 155 months.

#### 3. Patient and tumor characteristics

Patient and tumor characteristics were selected for their availability in SEER and their relevance to prognosis within each stage. Age refers to age at diagnosis throughout. Categories and their clinical rationale are listed below.

| Characteristic | Categories (reference first) | Stages | Reason for the grouping |
| --- | --- | --- | --- |
| Age at diagnosis | 18 to 49; 50 to 64; 65 to 74; 75 to 84; 85 years or older | I to III | Age 50 years is the usual threshold for early-onset CRC and was the starting age for routine screening in the United States during the study period. Ages 65, 75, and 85 years are common cut points in older populations, across which the risk of other-cause death rises steeply. |
| Primary site | Right colon (C18.0, C18.2 to C18.4); left colon (C18.5 to C18.7); rectosigmoid junction (C19.9); rectum (C20.9) | I to III | Right and left colon differ in embryologic origin, molecular features, and prognosis, and are conventionally divided at the splenic flexure. Rectal cancer is treated differently from colon cancer. The rectosigmoid junction lies between the two and was kept separate. |
| T category | Stage I: T1, T2. Stage II: T3, T4. Stage III: T1, T2, T3, T4 | I to III | AJCC 7th edition. T4a and T4b were combined, in line with the guideline definition of T4 as a high-risk feature and to keep enough patients in each stage. Stage III tumors recorded as T0 or TX (n = 297) were not compared. |
| N category | N1 (N1a, N1b, N1 not specified); N1c; N2 (N2a, N2b, N2 not specified) | III | AJCC 7th edition. N1c denotes tumor deposits without nodal metastasis and was kept separate from N1a and N1b. |
| Grade | G1 to G2; G3 to G4; unknown | I to III | Two-tier grading as recommended by the World Health Organization. Agreement between pathologists is poor for G1 vs G2, and G4 is rare. Patients with unknown grade were described but were not included in the standardized comparisons. |
| Histology | Adenocarcinoma NOS (ICD-O-3 8140); adenocarcinoma in a polyp or adenoma (8210, 8261, 8263); mucinous adenocarcinoma (8480, 8481); signet ring cell carcinoma (8490); other adenocarcinoma | I to III | Mucinous adenocarcinoma and signet ring cell carcinoma are separate subtypes in the World Health Organization classification. Adenocarcinoma in a polyp or adenoma indicates a tumor that arose in an adenoma. Signet ring cell carcinoma and other eligible adenocarcinomas were uncommon. They were not displayed separately in the main risk figures or in the subgroup risk tables. Table S5 identifies the categories supported for each factor-level test. |
| Lymph nodes examined | 12 or more; fewer than 12 | II | Guidelines require at least 12 nodes. Fewer than 12 nodes examined is an accepted high-risk feature in stage II and may indicate understaging. The analysis was restricted to patients with resected N0 disease and a classifiable node count (n = 34,166). |

Treatment variables (surgery, chemotherapy, and radiotherapy) were not used to define subgroups. Treatment is chosen after diagnosis and depends on the extent of disease and the condition of the patient. In addition, SEER records of chemotherapy and radiotherapy are incomplete and do not separate no treatment from unknown. Sex, race, Hispanic ethnicity, marital status, year of diagnosis, and the rural-urban classification of the county were used as adjustment variables in the standardized analysis and were not studied as subgroups.

#### 4. Landmark data

Each stage was analyzed separately at monthly landmarks from 0 through 60 months after diagnosis.[2,3] The risk set at landmark s comprised patients with recorded follow-up longer than s months. At month 0, 2,390 patients with zero completed months of follow-up were excluded, leaving 107,465 patients (32,657 in stage I, 35,291 in stage II, and 39,517 in stage III). The outcome window was the next 60 months, including the final month. Deaths preceded censoring when both were recorded in the same month. At the 60-month landmark, only patients diagnosed in 2010–2012 had potential follow-up for the complete window. Among survivors at this landmark, 49.3% in stage I, 49.2% in stage II, and 51.3% in stage III had been diagnosed in 2013–2015 (Table S1).

#### 5. Observed risks: Aalen–Johansen estimation

For each stage, each subgroup, and each landmark, the cumulative incidence of CRC death and of other-cause death over the next 60 months was estimated with the Aalen–Johansen estimator among the patients in the risk set, with death of unknown cause as a third competing event.[4] These estimates describe the risks observed in each group and keep the actual age and other characteristics of the group. They were used for the stage-level curves (Figure 1, Table S2), for the comparison of the two risks within subgroups and the summary measures (Figure 3), and for the monthly curves in Figure 4.

Confidence intervals were percentile intervals from 5,000 resamples of patients, drawn within each stage. Differences, sums, and ratios of risks were computed within each resample, so that their intervals take account of the correlation between the estimates. Estimates based on small numbers of patients or events were not reported.

#### 6. Standardized risks: regression models

Standardized risks were used to compare the levels of a characteristic in the same background population. A separate model was fitted for each stage, each characteristic, and each cause of death (CRC death and other-cause death), giving 16 combinations of stage and characteristic and 32 models.

*Outcome model.* The data from all landmarks were stacked. The outcome at each landmark was death from the given cause within the following 60 months. We fitted a direct binomial regression model with a logit link.[5,6] Landmark time entered as a restricted cubic spline with knots at 0, 20, 40, and 60 months. The characteristic of interest and age group were each allowed to interact with the spline, so that their associations with risk could change with time survived. Year of diagnosis, sex, race (White, Black, Asian or Pacific Islander, American Indian or Alaska Native, or unknown), Hispanic ethnicity, marital status (married or partnered;

never married; separated, divorced, or widowed; or unknown), and the rural-urban classification of the county of residence (from the Rural-Urban Continuum Code) entered as main effects. When age was the characteristic of interest, it was not entered a second time. At each landmark, the model was fitted in patients whose year of diagnosis allowed a complete 60-month window.

*Censoring weights.* Each observation was weighted by the inverse of the probability of remaining uncensored. This probability was estimated with Cox models for censoring, fitted separately for each year of diagnosis, with age group, sex, race, Hispanic ethnicity, marital status, county median household income, county rural-urban classification, and the characteristic of interest as covariates. County median household income was included in the censoring models but not in the outcome models, because the category with missing income had too few deaths for stable estimation of the outcome models. Patients with missing income remained in the analysis.

*Standardization.* At each landmark, the standardization population comprised survivors eligible for the corresponding stage- and characteristic-specific model, including survivors in all diagnosis years. For each level of the characteristic, we predicted risk for every eligible survivor at that level and averaged the predictions. The resulting category-specific risks therefore refer to the same distribution of adjustment variables.

*Separate modeling of characteristics.* The characteristics were not adjusted for each other. For example, the comparison of T categories was not adjusted for N category or grade. The results describe the total difference associated with a characteristic and do not show effects that are independent of the other tumor characteristics.

*Two comparisons.* For comparisons with a clinical reference category, the reference was the first category listed in section 3 (Tables S3, S4, S5, and S8a). For comparisons with the stage average (Figure 2, Figure S1, and Table S6), the same model predicted risk for each survivor at their observed characteristic level, and predictions were averaged. Patients with unknown grade (9.6% at diagnosis in stage I, 3.9% in stage II, and 4.2% in stage III) were excluded from grade models. Stage III patients with T0 or TX tumors (0.7%) were excluded from the T-category model. These exclusions applied to both the standardized category risks and the corresponding stage averages.

*Confidence intervals.* Confidence intervals were percentile intervals from 1,000 resamples of patients. In each resample, the censoring models and the outcome models were fitted again and the standardization population was rebuilt. Differences and changes in differences were computed within each resample.

#### 7. Tests

For each of 16 stage–characteristic combinations and each cause of death, we performed two Wald tests. The overall association test jointly assessed the main effect of each estimable nonreference category and its three interactions with the landmark-time spline. The temporal-change test jointly assessed changes from month 12 to months 36 and 60 in the standardized risk differences between estimable nonreference categories and the clinical reference category. Covariance matrices were estimated from patient-level bootstrap resamples. All statistical tests were two-sided. Holm adjustment was applied separately to the 32 overall association tests and the 32 temporal-change tests (Table S5).

#### 8. Summary measures

Three measures summarized how the two risks changed with time survived in each stage and subgroup. They were computed from the Aalen–Johansen estimates.

*Estimated crossover month.* The first observed landmark at which the estimated risk of other-cause death was at least as high as the risk of CRC death and remained so at all later observed landmarks through month 60. Zero indicates that this condition held from the initial landmark, and >60 indicates that it was not met within the study period. The gray segments in Figure 3A show pointwise 95% CIs for the between-cause risk difference that include zero.

*Change in combined risk.* The combined risk of CRC and other-cause death at the 60-month landmark minus the combined risk at the 12-month landmark. Deaths of unknown cause remained a separate competing event.

*Risk ratios.* The ratio in Figure 3C compares the 5-year risk of CRC death at the 60-month landmark with the corresponding risk at the 12-month landmark. A smaller ratio indicates a larger relative decline across the two landmark populations. For early-onset CRC (18–49 years), we also calculated the ratio of CRC death risk to other-cause death risk within the 60-month landmark. The latter ratios and their percentile CIs were calculated from paired Aalen–Johansen estimates within the same patient-level bootstrap samples (Table S7).

#### 9. Number of lymph nodes examined in stage II

This analysis included patients with stage II disease who had a resection, were recorded as N0, and had a classifiable number of examined nodes at baseline (n = 34,166). Patients with fewer than 12 nodes examined were compared with those with 12 or more. In the same cohort, T4 was compared with T3 disease and high-grade with low-grade tumors, so that the three high-risk features could be set side by side (Tables S8a and S8b). Observed and standardized risks were estimated as described in sections 5 and 6, except that the grade model was fitted among patients with known grade (n = 33,226 at baseline) and standardized to eligible survivors from the full 34,166-patient baseline cohort (including the 940 patients with unknown grade) to maintain a common denominator across all three features.

#### 10. Sensitivity analyses

We examined the sensitivity of the 60-month Aalen–Johansen estimates to assigning every death of unknown cause to CRC or to other causes (Table S10). We also truncated censoring weights at the 99th percentile and refitted the standardized models in patients diagnosed in 2010–2012. For the early-diagnosis analysis, the refitted models and the main models were standardized to the same early-diagnosis survivors at each landmark. Table S11 reports these comparisons at month 60. The stage II lymph node analysis was repeated in patients with colon cancer alone and after excluding those who received preoperative radiotherapy (Table S8b).

The extract lacked the cause-of-death field specific to COVID-19 and the calendar dates required for exact administrative censoring at the end of 2019 across all landmarks. The main

5-year estimates therefore include follow-up during the pandemic.

#### 11. Supplementary risk lookup

The lookup tool displays observed risks of CRC and other-cause death by time already survived. The tool is available at https://edc.medbit.cn/scale/colorectal.html. Patient profiles can be defined by age, primary site, and T category in stage I, by age, T category, number of lymph nodes examined, and primary site in stage II, and by age, N category, T category, and primary site in stage III. Characteristics are listed in order of priority and may be left unspecified.

Risks were estimated with the Aalen–Johansen method using the same outcome definitions as in the main analysis. The lookup table displays risks at 6-month landmarks from diagnosis through month 60, for horizons of 1, 3, and 5 years. The risk strip and assessment of sustained crossover use monthly landmarks from month 0 through month 60. Comparisons extend through the last consecutive landmark with sufficient data for the selected profile. Confidence intervals were percentile intervals from 1,000 resamples of patients within each stage. At each landmark, a profile requires at least 200 patients at risk and at least 20 deaths from known causes over the next 5 years, including at least 5 CRC deaths and 5 other-cause deaths. Otherwise, the tool removes the last specified characteristic in the order above until these criteria are met and lists the omitted characteristics. Shorter-term estimates are withheld if either cause accounts for fewer than 5 deaths within the corresponding interval. The tool reports averages for groups of patients with the same profile. It does not give predictions for individual patients.

#### 12. Software

All analyses were done in Python 3.12 with NumPy 2.3 and pandas 3.0.

### Supplementary Figures

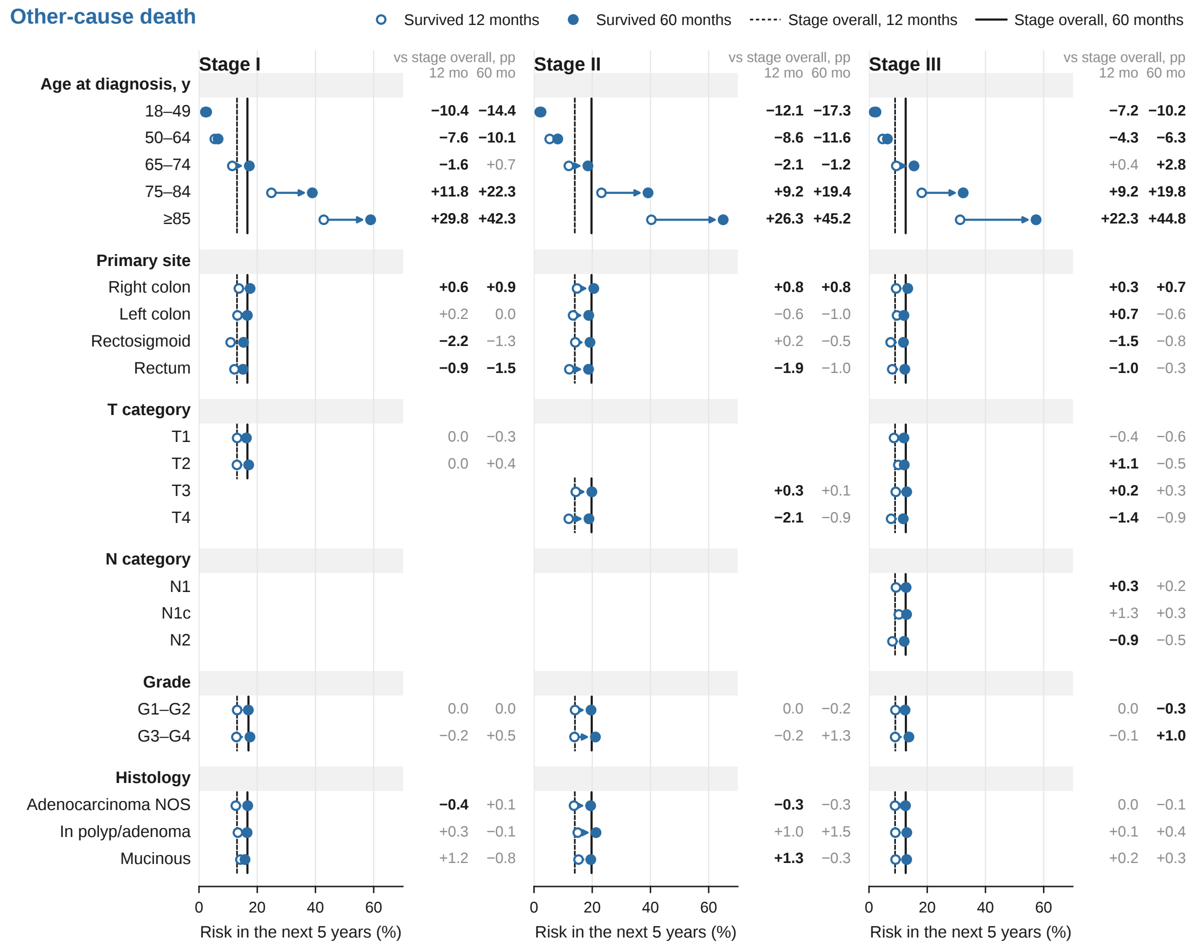


**Figure S1. Risk of other-cause death in the next 5 years after surviving 12 and 60 months, by patient and tumor characteristics.** Points show standardized risks at the 12-month (open circles) and 60-month (filled circles) landmarks. Arrows connect the estimates. Vertical lines mark the stage average at 12 months (dashed) and 60 months (solid), estimated in survivors eligible for the same characteristic-specific model. Columns give each subgroup’s risk minus the stage average in percentage points. Bold values indicate pointwise 95% CIs excluding zero. Blank rows denote categories not applicable to that stage. All three panels use the same risk scale.

Abbreviations: CI, confidence interval; NOS, not otherwise specified; pp, percentage points.

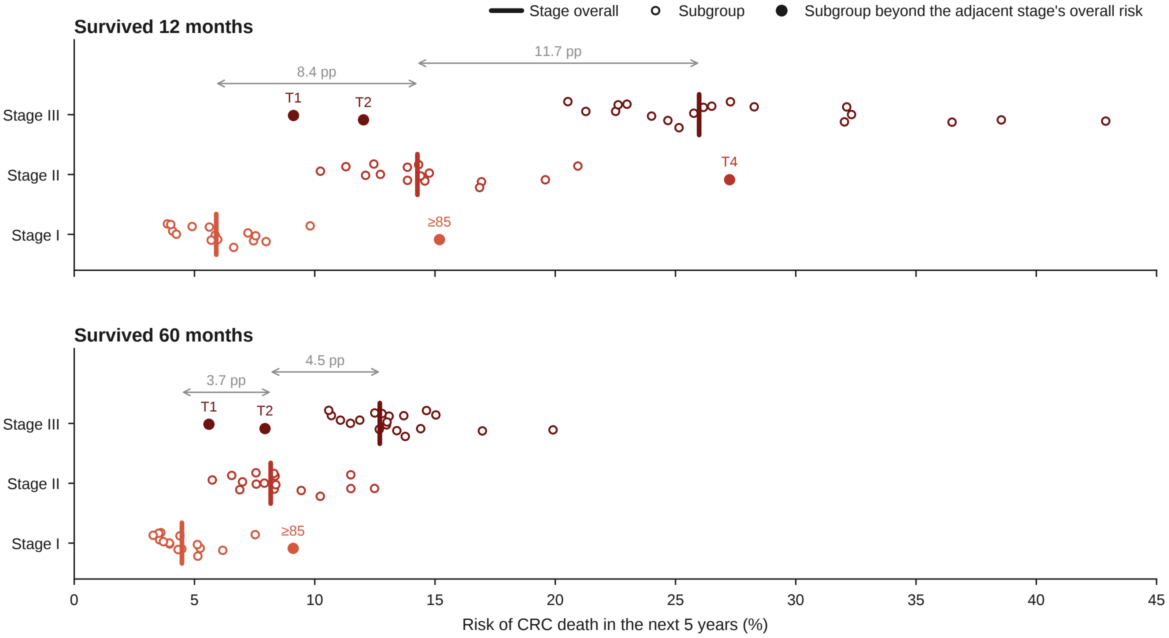


**Figure S2. Observed 5-year risk of CRC death across stages and subgroups after surviving 12 and 60 months.** Bars show stage averages and circles show subgroup risks, estimated by the Aalen–Johansen method. Filled circles identify subgroups whose risk lies beyond the average of the adjacent stage. Arrows show differences between stage averages.

Abbreviations: CRC, colorectal cancer; pp, percentage points.

### Supplementary Tables

Tables S1 to S11 are provided in a separate file (Supplementary_Tables.xlsx).

**Table S1.** Patients under follow-up and deaths within the 5-year window at selected landmarks, by stage.

**Table S2.** Five-year risks of CRC death and other-cause death at the 12-, 36- and 60-month landmarks, by subgroup (%).

**Table S3.** Standardized risk of other-cause death and differences versus clinical reference categories.

**Table S4.** Standardized risks and risk differences versus clinical reference categories at 12, 36 and 60 months, both causes of death.

**Table S5.** Overall association and temporal-change tests by stage, characteristic, and cause of death.

**Table S6.** Standardized risk in each subgroup compared with the corresponding model-based stage average (Figure 2 and Figure S1).

**Table S7.** Competing risks within subgroups, changes across landmarks, and ratios of risks.

**Table S8a.** Stage II high-risk features in patients with resected N0 disease and a classifiable node count ($n = 34,166$).

**Table S8b.** Sensitivity analyses comparing $<12$ versus $\geq 12$ lymph nodes examined in stage II.

**Table S9a.** Standardized risk differences between adjacent primary sites at the 60-month landmark.

**Table S9b.** Proportion of high-grade and mucinous tumors by primary site in stage III, at diagnosis and among 60-month survivors.

**Table S10.** Sensitivity to allocation of deaths of unknown cause, 60-month landmark.

**Table S11.** Sensitivity of standardized risk differences at the 60-month landmark.
